# Single-cell multi-omics reveal liver fibrosis-dependent genetic risk for diabetes mellitus

**DOI:** 10.64898/2026.12.28.26371618

**Authors:** Laura Maarit Pikkupeura, Benedicte Schultz Kapel, Malte Thodberg, Sofie Boesgaard Neestrup Hansen, Mikkel Parsberg Werge, Rikard Fred, Thomas Gade Koefoed, Kata Krizic, Shanshan He, Hanna Mandrup, Elias Badal Rashu, Liv Eline Hetland, Puria Nabilou, Anders Ellekaer Junker, Mira Thing, Marie Louise Therkelsen, Gianluca Mazzoni, Lea Mørch Harder, Birgitte Andersen, Nicolai J. Wewer Albrechtsen, Elisabeth Douglas Galsgaard, Lise Lotte Gluud, Torben Hansen

**Affiliations:** Novo Nordisk Foundation Center for Basic Metabolic Research, Faculty of Health and Medical Sciences, University of Copenhagen, Denmark; Research and Development, Novo Nordisk A/S, Denmark; Gastro Unit, Copenhagen University Hospital Hvidovre, Denmark; Novo Nordisk Foundation Center for Protein Research, Faculty of Health and Medical Sciences, University of Copenhagen, Denmark; Department of Clinical Biochemistry, Copenhagen University Hospital Bispebjerg and Frederiksberg, Denmark; Department of Clinical Medicine, Faculty of Health and Medical Sciences, University of Copenhagen, Copenhagen, Danmark

## Abstract

Co-occurrence of liver fibrosis and T2D increase the risk of detrimental outcomes in MASLD, yet the underlying mechanisms linking the two conditions are poorly understood. We employed single-cell multi-omics on liver biopsies across fibrosis stages and identified subpopulations of regenerative hepatocytes and activated stellate cells that selectively mediate genetic risk of T2D in MASLD patients with fibrosis. These findings suggest key cellular mediators of an adverse metabolic-fibrotic phenotype.

## Main text

Type 2 Diabetes Mellitus (T2D) and metabolic dysfunction-associated steatotic liver disease (MASLD) are both driven by insulin resistance and obesity. Up to 22% of MASLD patients have T2D and up to 70% of T2D patients have MASLD, with co-occurrence associated with poorer hepatic, cardiovascular and extrahepatic outcomes^1^. Hence, assessment of the risk of co-developing these diseases is critical for patient care.

Recent single-cell studies have outlined the cellular and gene regulatory changes in the human liver during development of MASLD with fibrosis and T2D, highlighting the role of stellate cells, lipid-associated macrophages (LAMs), and hepatocyte-cholangiocyte plasticity in the pathogenesis of both diseases^2–4^. Both MASLD and T2D have a strong genetic component (SNP heritability of up to 50% and 32% respectively)^5–8^, but it remains unexplored how this genetic component interacts with cell type-level genetic regulation to mediate disease risk.

In this study, we employ single-cell multi-omics on fresh frozen human liver biopsies to comprehensively integrate gene regulation with genetic variation and identify variants linked with T2D development in MASLD patients with liver fibrosis.

To profile cellular and molecular changes in the human liver during the progression of fibrosis in MASLD, we generated 10X Multiome data (paired snRNA-seq and snATAC-seq)^9^ using fresh frozen transjugular and percutaneous biopsies from the Copenhagen Cohort of MASLD (CocoMASLD)^10^, including 10 healthy controls and 45 MASLD patients with F0 to F4 fibrosis (**Fig. 1a**). We observed a similar cell type composition as previously described in scRNA-seq from human livers^2–4^, covering epithelial (hepatocytes and cholangiocytes), immune (Kupffer cells, monocyte derived macrophages/LAMs, T/NK, B, DCs and plasma cells) and stromal (endothelial and stellate cells) compartments **(Fig. 1b, Fig. S1)**. Two subpopulations were not present in healthy individuals but increased markedly in abundance during fibrosis progression: activated stellate cells and a subpopulation of fibrosis-specific hepatocytes (**Fig. 1c-d** and **Fig. S2**). The latter corresponds to a population of high plasticity epithelial cells that transdifferentiate between hepatocytes and cholangiocytes first identified by Gribben *et al*.^3,4^ (**Fig. S3a-b**).

**Figure 1:**
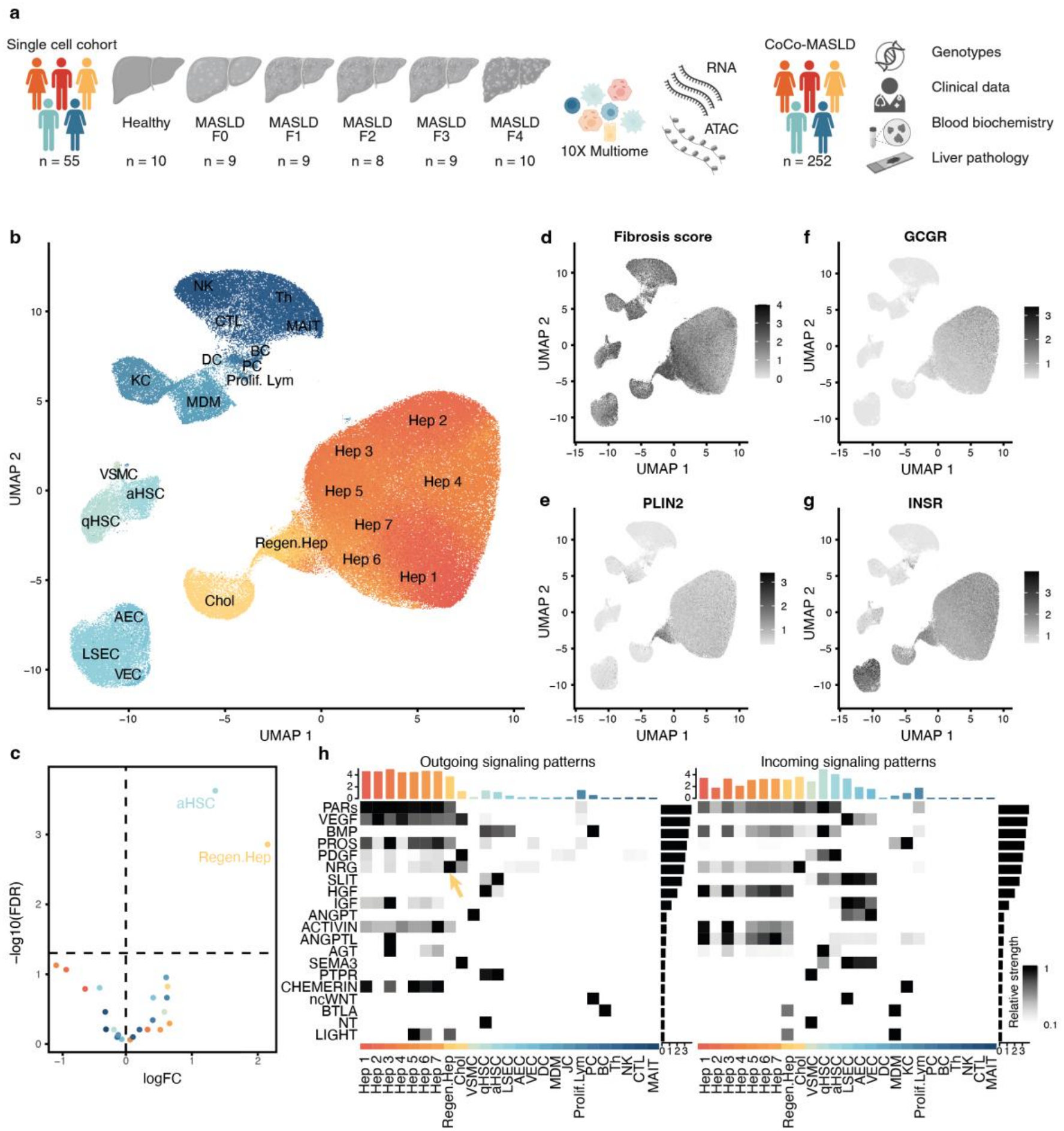
Regenerative hepatocytes are metabolically distinct from other hepatocytes. **a:** Overview of the CoCoMASLD cohort and 10X Multiome subset. **b:** UMAP based on snRNA showing cell clusters with cell types indicated in colors: Hep=Hepatocytes, Chol=Cholangiocytes, Regen.Hep=Regenerative hepatocytes, VSMC=Vascular smooth muscle cells, aHSC=activated stellate cells, qHSC=quiescent stellate cells (see **Fig. S1** for additional abbreviations). **c:** Volcano plot showing differential abundance analysis of cell clusters of F1-F2 vs F3-F4. Horizontal dashed line indicates significance at FDR < 0.05. **d:** UMAP as in **b**, with fibrosis score of patients indicated in color. **e-g:** UMAP as in **b**, with gene expression (normalized) of Perilipin 2 (*PLIN2*), glucagon receptor (*GCGR*) and insulin receptor (*INSR*) indicated in color. **h:** Cell-cell communication analysis via ligand (left rows) receptor (right rows) pairs across clusters (columns).

In addition to their regenerative potential, the regenerative hepatocytes showed several interesting metabolic changes: i) lower expression levels of perilipin 5 and higher expression levels of perilipin 2 (**Fig. 1e, S4a**), indicating reduced lipolysis, ii) lower expression levels of the glucagon receptor and higher expression levels of the insulin receptor (**Fig. 1f-g**), indicating changes in glycemic sensing and reduced beta-oxidation, and iii) depletion of general metabolic GO-terms (e.g. “organic acid metabolic process”) and upregulated signaling of GO-terms (e.g. “signal transduction”) indicating a shift from metabolism to cell signaling (**Fig. S3c-d)**. Furthermore, cell-cell ligand-receptor communication analysis showed that regenerative hepatocytes uniquely sent out neuregulin signaling to other hepatocytes and cholangiocytes (**Fig. 1h**). Neuregulin signaling via NRG1 has a liver protective effect by repressing lipogenesis and gluconeogenesis locally in the liver and stimulating secretion of FGF21^11^ (**Fig. S4b-c**). To investigate underlying gene regulation, we assessed transcription factor binding sites enrichment in open chromatin peaks and found that regeneration associated AP-1 factor binding sites (FOS-JUN) were enriched in both regenerative hepatocytes and activated stellate cells (**Fig. 2a**). Based on these observations, we hypothesized that the regenerative hepatocytes and activated stellate cells could be cellular mediators of T2D risk during MASLD and fibrosis by linking tissue regeneration and metabolic reprogramming.

**Figure 2:**
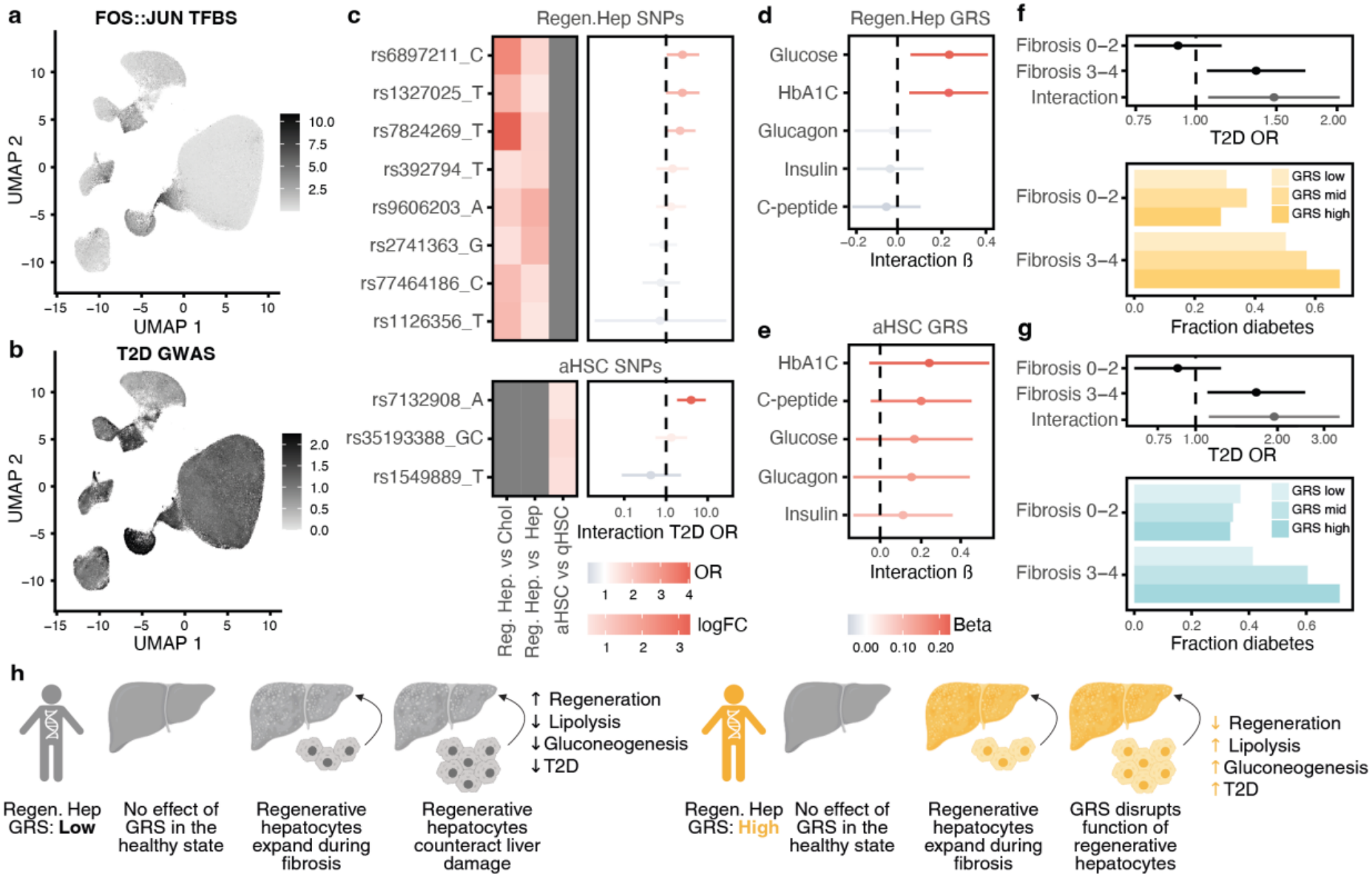
Regenerative hepatocytes and activated stellate cells mediate the genetic risk of T2D in liver fibrosis. **a:** UMAP as in **Fig. 1b**, with color indicating transcription factor activity (chromVAR Z-score) of FOS-JUN. **b:** UMAP as in **Fig. 1b**, with color indicating GWAS enrichment (SCAVENGE Trait Relevance Score) of Type 2 Diabetes (T2D). **c:** Differential accessibility (log2-fold changes) of cell type-specific snATAC-Seq peaks of each SNP (left) and association (interaction odds ratio) of each SNP with T2D (right). **d-e:** Association (interaction *β*-coefficient) of cell type-specific Genetic Risk Scores (GRSs) with clinical phenotypes for regenerative hepatocytes (**d**) and activated stellate cells (**e**). **f-g:** Bar plots show frequency of T2D in low-medium-high GRS groups stratified by fibrosis level for regenerative hepatocytes (**f**) and activated stellate cells (**g**), with forest plots showing corresponding base and interaction odds ratios. **h:** Proposed model of T2D genetic risk in liver fibrosis: The cell type-specific GRSs only predispose to T2D when fibrosis-specific cell types are already present.

To investigate this, we used the open chromatin data to calculate enrichment of T2D GWAS data across cell types of the liver^8^ and observed enrichment in both regenerative hepatocytes and activated stellate cells **(Fig. 2b)**. To uncover individual genetic variants with a strong contribution to this genome-wide signal, we extracted SNPs in open chromatin peaks that were robustly more accessible in either regenerative hepatocytes or activated stellate cells and identified 8 and 3 genetic variants, respectively (**Fig. 2c**). To aggregate their genetic effects, we constructed regenerative hepatocyte- and activated stellate cell-specific Genetic Risk Scores (GRSs) (**Fig. S5**). The interaction between regenerative hepatocyte GRS and fibrosis was highly associated with blood glucose and HbA1c, while activated stellate-cell specific GRS and fibrosis did not have significant interactions with glycemic traits **(Fig. 2d-e)** across the CocoMASLD cohort (n=252, **Fig. 1a**). Intriguingly, both GRSs were highly associated with the incidence of T2D, but only at higher fibrosis stages **(Fig. 2c+f+g)**, with interaction *P-value=0*.*020* in the regenerative hepatocyte GRS and *P-value=0*.*018* in the activated stellate cell GRS.

Together, these results indicate that the T2D genetic risk carried by these SNPs is specifically mediated via changes in gene regulation in regenerative hepatocytes and activated stellate cells. As these subpopulations are not present in the healthy liver, the T2D genetic risk is therefore only realized after the patient has already developed fibrosis (**Fig. 2h**).

Our findings do not directly point to discrete molecular mechanisms of actions governing this interaction effect. All 11 genetic variants employed were non-coding and thus likely to cause moderate changes in gene expression of nearby genes. For the regenerative hepatocytes, the mechanism is likely both the direct regenerative effect contribution and signaling via neuregulin and other pathways, which can act both intra- and extrahepatically.

More broadly, these results suggest that genetic risk for metabolic disease can remain latent until a permissive cell state emerges during fibrosis progression, implying that genetic risk prediction may need to be conditioned on disease stage or cell-state composition rather than treated as fixed. Disease-stratified single-cell multi-omics offers a route to identifying such conditional risk variants across other tissues and comorbidities.

## Data Availability

The datasets generated and analysed during the current study that include individual patient-level data are not publicly available due to Danish legislation, which does not permit sharing without thorough anonymisation and prior approval. Selected anonymised data supporting the main findings are available from the corresponding author upon reasonable request.

---

**Figure S1:**
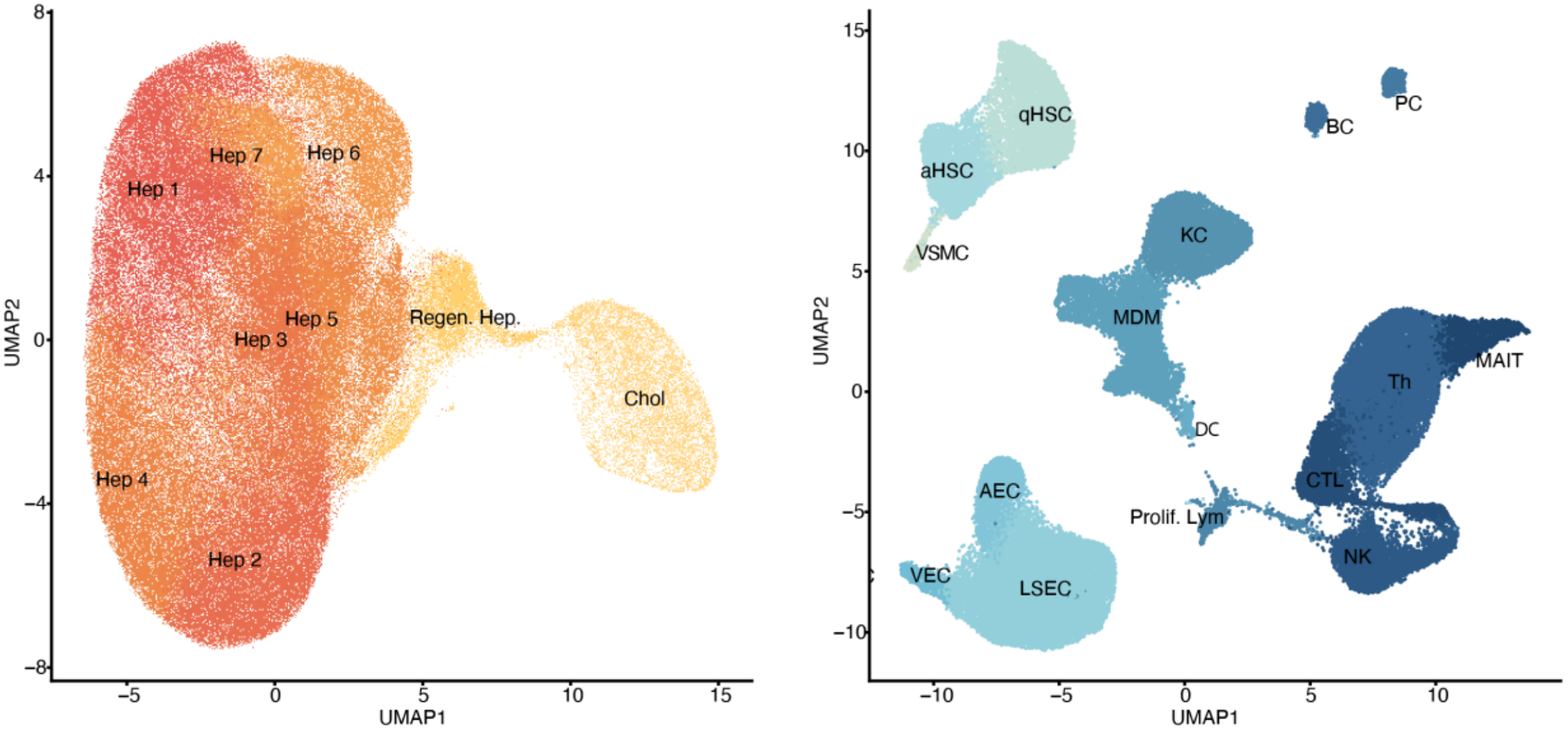
Detailed snRNA-Seq UMAPs by compartment. UMAP as in **Fig. 1b**, for only the endodermal (left) and mesodermal (right). Abbreviations: Hep=Hepatocytes, Chol=Cholangiocytes, Regen.Hep=Regenerative hepatocytes, VSMC=Vascular smooth muscle cells, aHSC=activated stellate cells, qHSC=quiescent stellate cells, AEC=arterial epithelial cells, VEC=venous endothelial cells, LSEC=Liver sinusoidal endothelial cells NK=Natural Killer cells, Th=T helper cells, CTL=Cytotoxic T cell, MAIT=Mucosal-associated invariant T cells, BC=B cells, DC=Dendritic cells, PC=Plasma cells, Prolif. Lym=Proliferating lymphocytes, KC=Kupffer cells, MDM=Monocyte-derived macrophages

**Figure S2:**
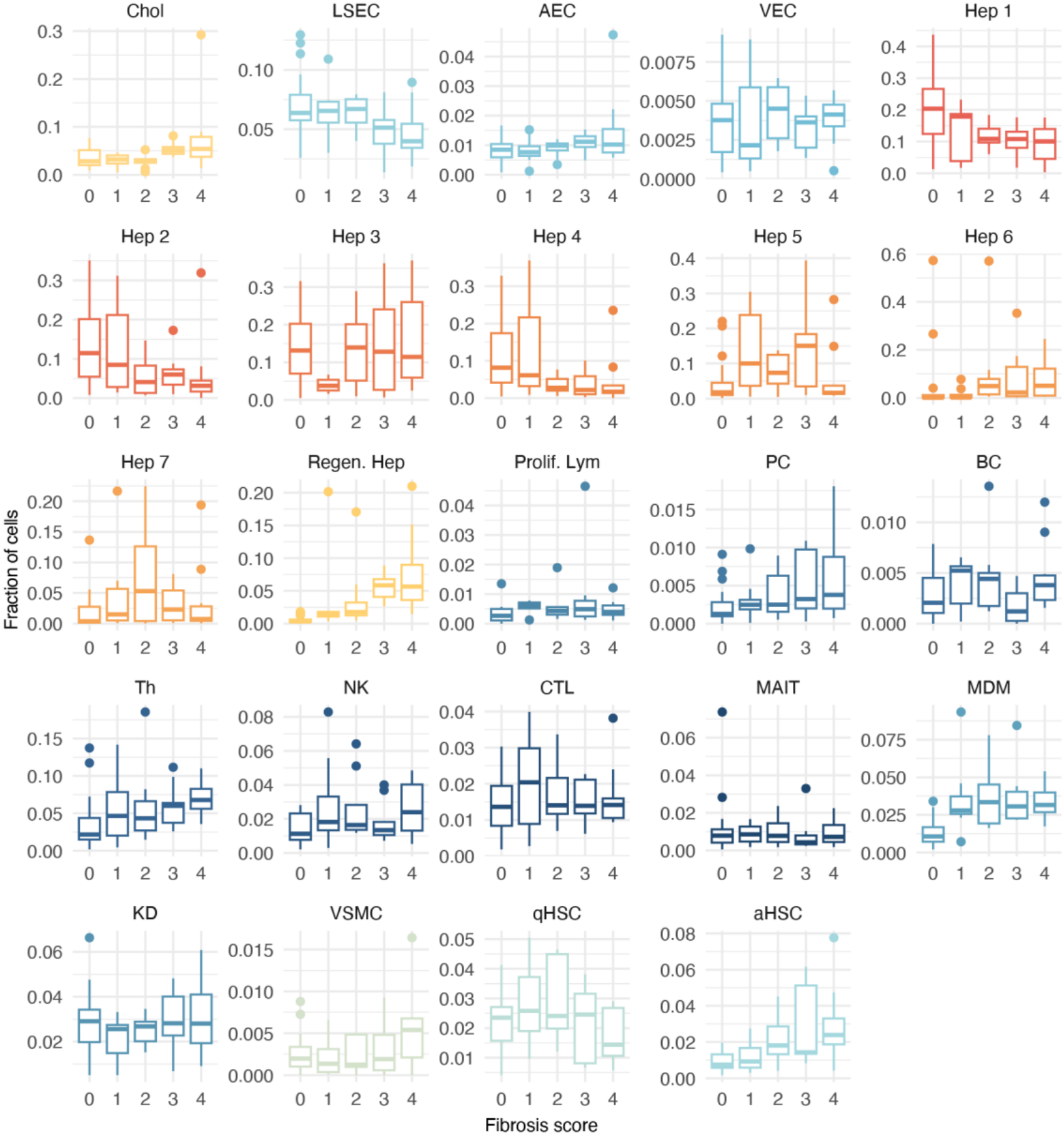
Detailed relative cell type abundance changes during fibrosis. Boxplots show relative abundance (y-axis) for each biopsy of each cell type (panels) across fibrosis stage (x-axis)

**Figure S3:**
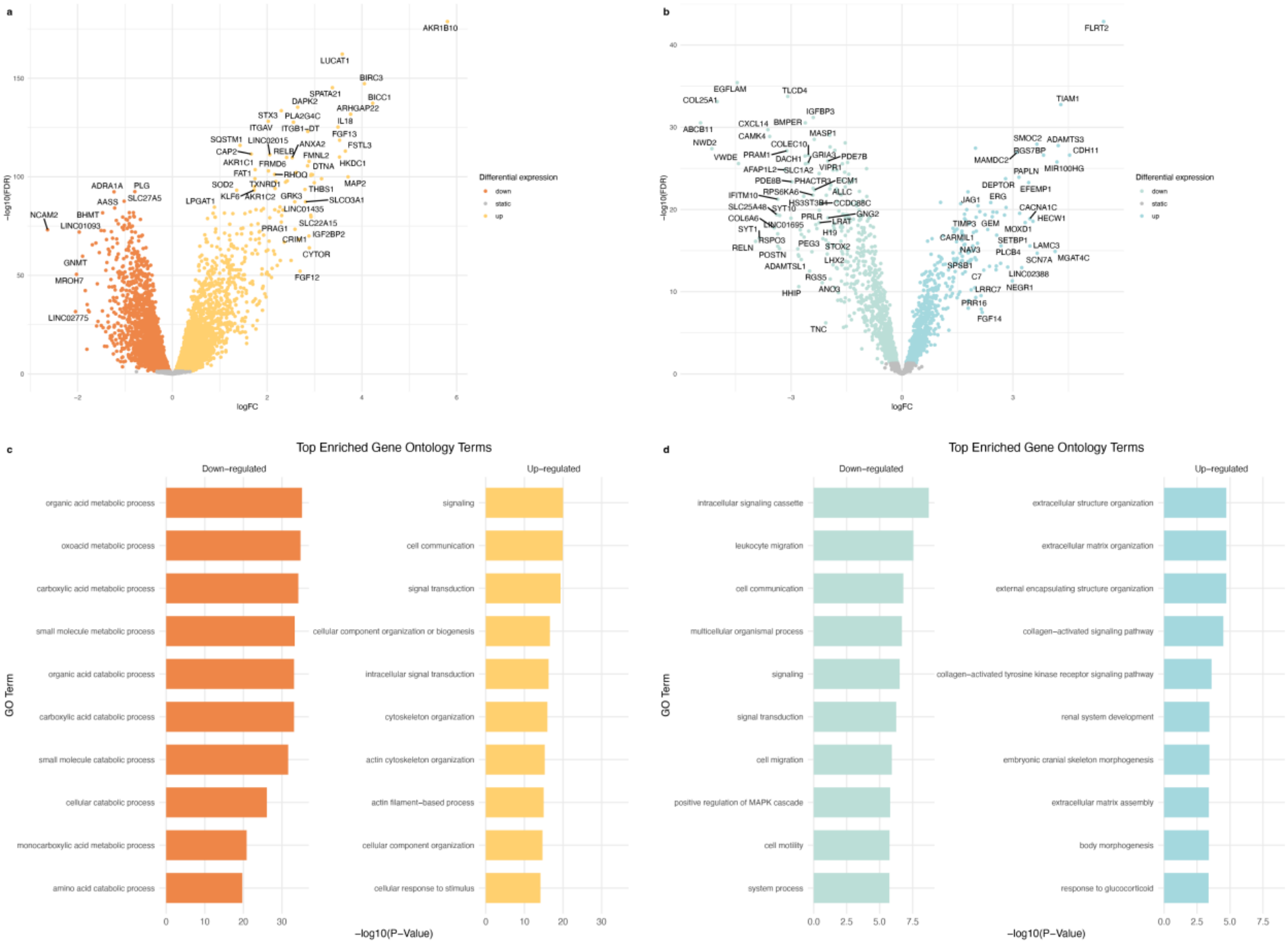
Differential expression and GO-term enrichment for activated stellate cells and regenerative hepatocytes. **a-b:** Volcano plot of differential expression for comparing activated stellate cells vs inactive stellate cells (left) and regenerative hepatocytes vs all other hepatocytes (right). **c-d:** Corresponding GO-term enrichment analysis for differential expression analyses in **a-b**.

**Figure S4:**
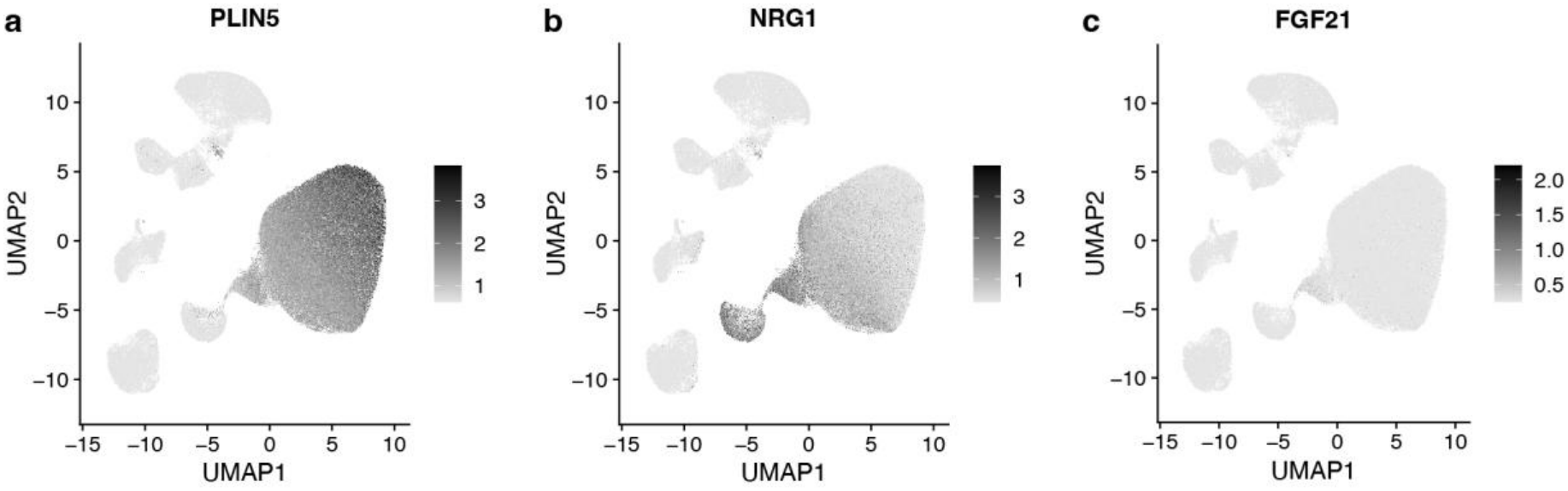
Gene expression. **a-c:** UMAP as in **Fig. 1b**, with gene expression (normalized) of Perilipin 5 (PLIN5), Neuregulin 1 (NRG1) and Fibroblast growth factor (FGF21) indicated in color.

**Figure S5:**
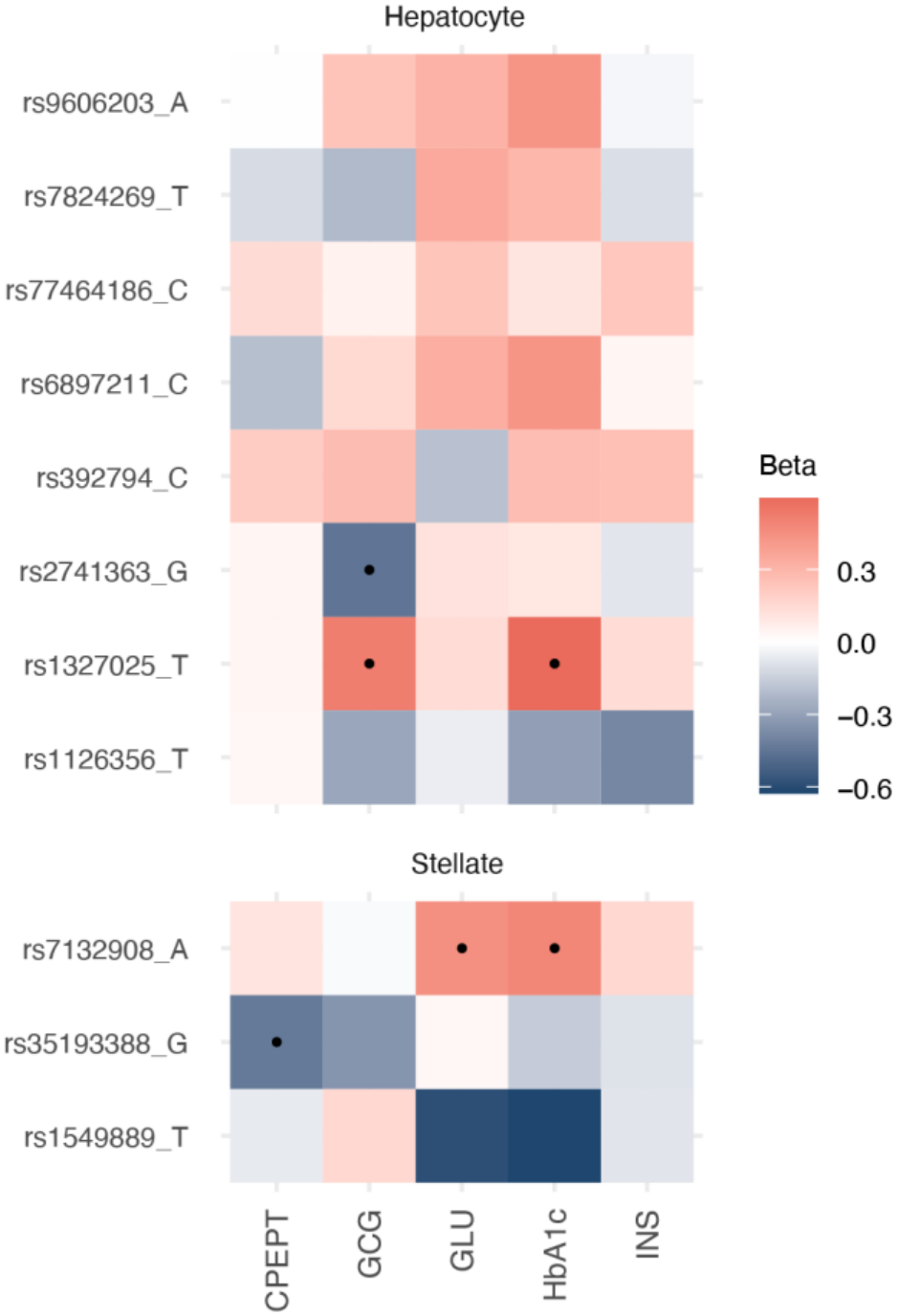
Association of individual cell type-specific GRS SNPs with metabolic traits. Regression results (Interaction Beta) as in **Fig. 2** for each SNP of the cell type specific GRSs.

## Methods

### CocoMASLD cohort

Copenhagen Cohort of MASLD (CoCoMASLD, formerly the FLINC (Fatty Liver Disease in Nordic Countries) cohort; ClinicalTrials.gov: NCT04340817, H-17029039) comprises patients referred to the gastroenterology department at Copenhagen University Hospital Hvidovre, Denmark. Both patients and healthy volunteers were included in the CocoMASLD cohort. Patients with MASLD were included based on a broad clinical assessment, including a liver biopsy and rule out of other liver diseases. Scores for steatosis and fibrosis were assessed based on histology according to the pathology description, while lobular inflammation and ballooning was assessed as yes/no to differentiate metabolic dysfunction-associated steatohepatitis (MASH) from MASLD. C-peptide (CPEPT) and insulin (INS) were analyzed by electrochemiluminescence immunoassays, while glucose (GLU) was analyzed by an enzymatic method based on hexokinase, all run at ROCHE Diagnostics, Cobas 8000, at Bispebjerg Hospital together. Glucagon (GCG) analyzed by a two-site sandwich ELISA technique, at Bispebjerg Hospital. HbA1c was measured under standard clinical practice as part of the inclusion assessment. 55 human liver biopsies from CoCoMASLD were selected for 10X Multiome (snRNA and snATAC) sequencing. The samples were randomized and chosen to have balanced representation of sex and fibrosis stage. Clinical data, genotypes, blood biochemistry and liver pathology from 252 patients included in the cohort were used for GRS associations.

### Nuclei extraction and sequencing

Human liver needle biopsies were lyzed using 1 ml NP40 lysis buffer (10mM Tris-HCl pH 7.4, 10mM NaCl, 3mM MgCl_2_, 0.1% NP40 Thermo Fisher #85124, 1mM DTT, 0.08U/µl Roche Protector RNase inhibitor) and homogenized using tissue douncers with pestle B (Merck, D8938-1SET) for 5 min on ice. Following lysis, the samples were filtered using pre-wet 40 µm mini strainers (Pluriselect, 43-10040-40). The nuclei were then centrifugated at 500 rcf, 5 min, 4°C with slow deceleration. The supernatant was removed and the pellet was washed with 1 ml wash buffer (10mM Tris-HCl, 10mM NaCl, 3mM MgCl_2_, 1% BSA, 0.1% Tween-20, 1mM DTT, 0.08 U/µl Roche Protector RNase inhibitor). The nuclei were incubated in the wash buffer for 15 min on ice and then centrifugated at 500 rcf, 5 min, 4°C with slow deceleration. The pellet was resuspended in 400 µl wash buffer with 2µl 7AAD (1mg/ml, SML1633-1ML, Sigma Aldrich). The nuclei were incubated for 5 min on ice and then FACS sorted using a 70 µm nozzle (Sony Cell Sorter SH800S) into a 2.0 ml tube with BSA and RNase inhibitor to reach a final concentration of 1% and 1U/µl, respectively. We aimed for sorting 100,000 nuclei per biopsy, split across 4 tubes (25,000 nuclei per sample per tube). In each tube up to 8 samples were multiplexed to reduce batch effects (8×25,000 nuclei per tube). The final tubes with multiplexed samples were diluted up to 1.5 ml with wash buffer and centrifugated at 500 rcf, 5 min, 4°C with slow deceleration. The pellet was washed with 1 ml wash buffer and centrifugated at 500 rcf, 5 min, 4°C with slow deceleration. Most of the supernatant was removed except a small volume of around ∼25µl. The nuclei contractions were estimated using 1 µl of the suspension mixed with 9 µl of 0.4% Trypan Blue which was counted on Bürker Chambers. The nuclei solution was split across a number of 10X reactions based on the nuclei concentration. Up to 27,750 nuclei were prepared per 10X reaction for tagmentation and the following 10X Multiome protocol (CG000338) was conducted.

### 10X Multiome processing

Reads were aligned to the human GRCh38 reference with Cell Ranger ARC, and ambient RNA was removed from the gene expression counts with CellBender. The 10X Multiome data were then processed with multiomeR^9^. Briefly, the pipeline assigned nuclei to donors by genotype and removed low-quality nuclei and doublets. It normalized, integrated and clustered nuclei, labeled major cell types from marker genes, called ATAC peaks for each cluster, and combined the two modalities by weighted nearest neighbors. Finally, it scored each nucleus for transcription factor activity via chromVAR and GWAS enrichment via gchromVAR and SCAVENGE^12–41^. The code and configuration that produced the data used here, with all parameters, are public as tag CoCoMASLD-freeze-2.24 in the multiomeR GitHub repository (https://github.com/koefoeden/multiomeR/tree/CoCoMASLD-freeze-2.24).

### Compartment subclustering

Output from multiomeR were further subclustered into major compartments by splitting the RNA modality of the data based on the embryonic germ layer the cell types are derived from to endodermal and mesodermal cells (**Fig 1**) with Seurat using settings identical to the multiomeR except for leiden clustering we used algorithm = 4 and resolution = 0.5 for mesodermal cells and algorithm = 4 and resolution = 0.3 for endodermal cells. The subcompartment UMAPs were generated with dims = 1:10, n.neighbors = 50, min.dist = 0.3 settings.

### Differential cell type abundance analysis

To test for changes in cell type composition associated with fibrosis severity, we performed a differential abundance analysis using a negative binomial generalized linear model framework as implemented in *edgeR*^42^ (v4.6.3). For each donor, we computed the number of cells assigned to each of the annotated cell type labels, generating a cell type × donor count matrix. Cell types with fewer than 500 cells summed across all donors, and donors with fewer than 500 cells summed across all cell types, were excluded from downstream analysis, retaining 24 cell types and 54 donors. Count data were modeled using *edgeR*’s pseudo-bulk framework. A design matrix was constructed to model cell type abundance as a function of donor sex, age, and fibrosis status (fibrosis score 2-4 vs. 0-1). Dispersions were estimated using estimateDisp() with no dispersion–abundance trend fitted (trend = “none”), due to the limited number of cell type features in this analysis. Quasi-likelihood F-tests were performed using glmQLFit() with robust empirical Bayes moderation of the quasi-likelihood dispersions (robust = TRUE) and an abundance-dependent trend on the prior variance (abundance.trend = TRUE), followed by glmQLFTest() on the fibrosis status coefficient. P-values were adjusted for multiple testing across cell types using the Benjamini-Hochberg procedure to control the false discovery rate (FDR).

### Pseudobulk differential expression analysis

To identify genes differentially expressed by the regenerative hepatocyte cluster relative to other hepatocyte subclusters, and by the activated stellate cluster relative to a comparator stellate subcluster we generated donor-level pseudobulk expression profiles for each cluster using Seurat2PB() from *edgeR*^42^ (v4.6.3), summing counts across cells within each donor-cluster combination. Pseudobulk samples with library sizes below 5×10^4^ reads were excluded from downstream analysis. Gene symbols were mapped to Entrez identifiers using the *org*.*Hs*.*eg*.*db* annotation package^43^, and genes without a matching Entrez ID were discarded. Library sizes were normalized using normLibSizes(). For each of the two comparisons (hepatocyte and stellate lineages), the corresponding pseudobulk samples were subset, and genes were retained only if they passed expression filtering via filterByExpr()(group = cluster, min.count = 10) within that subset. Normalization factors were calculated using calcNormFactors(). A design matrix was constructed for each lineage subset modeling cluster identity and donor identity as covariates (∼ 0 + cluster + donor_id). A common dispersion was estimated using estimateGLMCommonDisp(), and quasi-likelihood negative binomial models were fitted using glmQLFit() with robust empirical Bayes moderation of dispersion estimates (robust = TRUE). For the hepatocyte lineage, we tested for genes differentially expressed in regenerative hepatocytes relative to the mean of the other remaining hepatocyte clusters (Hep 1 – Hep7). For the stellate lineage, we tested for genes differentially expressed between activated and quiescent stellate cells. Both contrasts were evaluated using glmQLFTest(). Results were FDR-adjusted by the Benjamini-Hochberg method as implemented by default in *edgeR*. Gene Ontology and KEGG pathway enrichment among differentially expressed genes for each comparison were assessed using goana() and kegga() (*edgeR*), respectively, restricted to *Homo sapiens* annotations.

### Cell-cell communication analysis

To infer cell-cell communication networks, we used *CellChat*^44^ (v2.2.0.9001). Gene expression counts were log-normalized (NormalizeData(), scale factor = 10,000) prior to analysis. A CellChat object was created from the normalized RNA expression matrix and cell metadata, with cells grouped by cluster identity. Cell-cell communication was inferred using the “Secreted Signaling” subset of the CellChatDB human ligand-receptor interaction database. Signaling genes were subset from the full expression matrix (subsetData()), and genes and ligand-receptor interactions with evidence of over-expression within cell groups were identified using identifyOverExpressedGenes() and identifyOverExpressedInteractions(), respectively. Communication probabilities between cell groups were computed for each ligand-receptor pair using the trimean method (computeCommunProb(type = “triMean”)), and pathway-level communication probabilities were subsequently calculated using computeCommunProbPathway(). Prior to computing communication probabilities, gene expression values were projected onto a protein-protein interaction network (projectData(), using the human PPI network provided with CellChat) to reduce the impact of dropout on the sparse single-cell expression data. Cell-group-level and pathway-level communication networks were aggregated using aggregateNet(). To characterize the signaling roles of individual cell groups, network centrality measures were computed on the inferred signaling network using netAnalysis_computeCentrality(). Dominant senders and receivers of signaling were visualized by relative signaling strength for outgoing and incoming communication patterns using netAnalysis_signalingRole_heatmap().

### Pseudobulk differential chromatin accessibility analysis

To identify differentially accessible peaks associated with the regenerative hepatocytes and the activated hepatic stellate cells, we generated donor-level pseudobulk ATAC accessibility profiles for each cluster using PseudobulkExpression() (*Seurat*, v5.3.0), aggregating raw peak counts across cells within each donor–subcluster combination. Pseudobulk accessibility counts were analyzed using *edgeR*^42^ (v4.6.3). For the regenerative hepatocytes, we tested for peaks differentially accessible relative to (i) the mean of the remaining hepatocyte subclusters and (ii) cholangiocytes. For the hepatic stellate lineage, we tested for peaks differentially accessible between activated and quiescent hepatic stellate cells using a joint subset of the two corresponding pseudobulk sample groups. Within each subset, peaks were retained if they passed expression filtering via filterByExpr() (group = cluster identity, min.count = 5), and library size normalization factors were calculated using calcNormFactors(). A design matrix was constructed modeling cluster identity and donor identity as a covariate (∼ 0 + cluster + donor_id). A common dispersion was estimated using estimateGLMCommonDisp(), and quasi-likelihood negative binomial models were fitted using glmQLFit() with robust empirical Bayes moderation of dispersion estimates (robust = TRUE). Contrasts were defined to compare regenerative hepatocytes to the average of the remaining hepatocyte subclusters, regenerative hepatocytes to cholangiocytes, and activated to quiescent hepatic stellate cells, and were evaluated using glmQLFTest(). Results were FDR-adjusted by the Benjamini-Hochberg method as implemented by default in *edgeR*.

### Cell type-specific GRS and fibrosis interaction and glycemic phenotype association analysis

To test whether genetic variants located within regions of differential chromatin accessibility specific to the regenerative hepatocyte or activated stellate clusters were associated with type 2 diabetes (T2D) and related glycemic traits in a fibrosis specific manner, we constructed unweighted genetic risk scores (GRS) from single nucleotide polymorphisms (SNPs) previously associated with T2D^8^. We overlaid cell type specific ATAC peaks (FDR < 0.05 and logFC > 0.5) with variants in the credible sets of the Open Targets Platform (release 26.03), retrieved through multiomeR^9^. Open Targets fine-mapped the T2D GWAS (GWAS Catalog GCST90492734) with PICS, which estimates each variant’s posterior inclusion probability (PIP) from the reported lead variants and linkage disequilibrium^45^. We kept SNPs with PIP > 0.01 and if multiple SNPs in a locus overlapped ATAC peaks, we kept the one with the highest PIP. Genotype data were merged with donor identifiers and phenotype data from the CoCo-MASLD cohort. An unweighted GRS was calculated for each individual as the sum of risk allele dosages (0, 1, or 2) across eight regenerative hepatocyte-associated SNPs (GRS_regen_hep: rs6897211, rs7824269, rs2741363, rs1327025, rs9606203, rs392794, rs1126356, rs77464186) and, separately, across three activated hepatic stellate cell-associated SNPs (GRS_aHSC: rs1549889, rs7132908, rs35193388). Fibrosis severity was dichotomized as Kleiner fibrosis score 3-4 versus 0-2, since the regenerative hepatocytes and activated stellate cells are abundant in biopsies with fibrosis score 3-4. The analysis cohort was restricted to individuals with European ancestry, MASLD, and available liver pathology scores. Associations between each GRS and binary clinical phenotypes were tested using logistic regression models including a GRS × fibrosis status interaction term and adjusting for age and sex. For continuous glycemic traits (C-peptide, glucose, insulin, glucagon, and HbA1c), log-transformed and scaled trait values were modeled using linear regression with the same GRS × fibrosis interaction structure and covariates. In both cases, the GRS × fibrosis interaction coefficient was extracted along with its standard error and 95% confidence interval, and interaction p-values across traits were adjusted for multiple testing using the Benjamini-Hochberg method to control the false discovery rate. To further explore diabetes risk associated with the regenerative hepatocyte GRS, we additionally fit a logistic regression model of prevalent T2D as a function of the GRS, fibrosis status, their interaction, and age and sex as covariates. Conditional odds ratios for the GRS were derived at each level of fibrosis status (fibrosis score 0–2 and fibrosis score 3–4) by combining the main and interaction coefficients and their associated variance-covariance terms, with 95% confidence intervals calculated on the log-odds scale. To assess whether associations with T2D and glycemic traits were driven by individual variants rather than the aggregate GRS, the same interaction models (logistic for binary traits, linear for continuous traits) were additionally fit separately for each of the 11 GRS-constituent SNPs.

## Notes

### Competing Interest Statement

The study was funded by Novo Nordisk. LLG reports consultancy with Novo Nordisk, Pfizer, Becton Dickinson, AstraZeneca and Boehringer Ingelheim; research funding from Alexion, Sobi, Gilead, Novo Nordisk, Immunovia and Pfizer; and speaker honoraria from Norgine, Novo Nordisk, Sobi and AstraZeneca.
TH reports research funding from Novo Nordisk and GSK; and speaker honoraria from GSK. BSK, MLT, GM, LMH, BA,EDG are employees of Novo Nordisk. Other authors declare no competing interests.

### Author Declarations

Ethics committee of Regional Committee on Health Research Ethics, Hovedstaden, Denmark gave ethical approval for this work (H-17029039).

### Funding

- Novo Nordisk (Denmark)
- Novo Nordisk Foundation: NNF18CC0034900, NNF23SA0084103

## References

1. Tachi, K., Agyei-Nkansah, A., Atiase, Y., Forkuo, B. & Agyen-Frimpong, V. A. Interplay between MASLD, obesity and type 2 diabetes: epidemiology, shared pathways and clinical implications. Open Access.

2. Fred, R. G. et al. Single-cell transcriptome and cell type-specific molecular pathways of human non-alcoholic steatohepatitis. Sci. Rep. 12, 13484 (2022).

3. Gribben, C. et al. Acquisition of epithelial plasticity in human chronic liver disease. Nature 630, 166–173 (2024).

4. Galanakis, V. et al. Transcriptomic and epigenetic mechanisms controlling cholangiocyte transdifferentiation into hepatocytes. J. Hepatol. 84, 618–630 (2026).

5. Loomba, R. et al. Heritability of Hepatic Fibrosis and Steatosis Based on a Prospective Twin Study. Gastroenterology 149, 1784–1793 (2015).

6. Jamialahmadi, O. et al. Partitioned polygenic risk scores identify distinct types of metabolic dysfunction-associated steatotic liver disease. Nat. Med. 30, 3614–3623 (2024).

7. Almgren, P. et al. Heritability and familiality of type 2 diabetes and related quantitative traits in the Botnia Study. Diabetologia 54, 2811–2819 (2011).

8. Suzuki, K. et al. Genetic drivers of heterogeneity in type 2 diabetes pathophysiology. Nature 627, 347–357 (2024).

9. Koefoed, T. G. et al. multiomeR: a pipeline for reproducible analysis of large-scale single-nucleus Epi Multiome datasets. bioRxiv 2026.10.14.759117 (2026) doi:10.64898/2026.10.14.759117.

10. Wojciechowska, M. et al. Decoding fibrosis: Transcriptomic and clinical insights via AI-derived collagen deposition phenotypes in MASLD. Hepatology (2026).

11. Zhang, P. et al. NRG1-Fc improves metabolic health via dual hepatic and central action. JCI Insight 3, e98522 (2018).

12. Huang, Y. & others. Vireo: Bayesian demultiplexing of pooled single-cell RNA-seq data without genotype reference. Genome Biol. 20, 273 (2019).

13. Yu, F. et al. Variant to function mapping at single-cell resolution through network propagation. Nat. Biotechnol. 40, 1644–1653 (2022).

14. Melville, J. Uwot: The Uniform Manifold Approximation and Projection (UMAP) Method for Dimensionality Reduction. (2026). doi:10.32614/CRAN.package.uwot.

15. Fleming, S. J. & others. Unsupervised removal of systematic background noise from droplet-based single-cell experiments using CellBender. Nat. Methods 20, 1323–1335 (2023).

16. Andreatta, M. & Carmona, S. J. UCell: Robust and scalable single-cell gene signature scoring. Comput. Struct. Biotechnol. J. 19, 3796–3798 (2021).

17. Stuart, T., Srivastava, A., Madad, S., Lareau, C. A. & Satija, R. Single-cell chromatin state analysis with Signac. Nat. Methods 18, 1333–1341 (2021).

18. Parks, B. & Greenleaf, W. Scalable high-performance single cell data analysis with BPCells. bioRxiv https://doi.org/10.1101/2025.03.27.645853 (2025) doi:10.1101/2025.03.27.645853.

19. Buniello, A. et al. Open Targets Platform: facilitating therapeutic hypotheses building in drug discovery. Nucleic Acids Res. 53, D1467–D1475 (2025).

20. Hafemeister, C. & Satija, R. Normalization and variance stabilization of single-cell RNA-seq data using regularized negative binomial regression. Genome Biol. 20, 296 (2019).

21. Dolgalev, I. Msigdbr: MSigDB Gene Sets for Multiple Organisms in a Tidy Data Format. (2026). doi:10.32614/CRAN.package.msigdbr.

22. Schep, A. Motifmatchr: Fast Motif Matching in R. (2025). doi:10.18129/B9.bioc.motifmatchr.

23. Zhang, Y. et al. Model-based Analysis of ChIP-Seq (MACS). Genome Biol. 9, R137 (2008).

24. Ritchie, M. E. et al. limma powers differential expression analyses for RNA-sequencing and microarray studies. Nucleic Acids Res. 43, e47 (2015).

25. Baranasic, D. JASPAR2024: Data Package for JASPAR Database (Version 2024). (2024). doi:10.18129/B9.bioc.JASPAR2024.

26. Ulirsch, J. C. et al. Interrogation of human hematopoiesis at single-cell and single-variant resolution. Nat. Genet. 51, 683–693 (2019).

27. Patikas, N. et al. Integration of large, complex single-cell datasets with Harmony2. bioRxiv https://doi.org/10.64898/2026.03.16.711825 (2026) doi:10.64898/2026.03.16.711825.

28. Hao, Y. et al. Integrated analysis of multimodal single-cell data. Cell 184, 3573–3587.e29 (2021).

29. Brooks, M. E. & others. glmmTMB Balances Speed and Flexibility Among Packages for Zero-inflated Generalized Linear Mixed Modeling. R J. 9, 378–400 (2017).

30. Traag, V. A., Waltman, L. & van Eck, N. J. From Louvain to Leiden: guaranteeing well-connected communities. Sci. Rep. 9, (2019).

31. Korsunsky, I. et al. Fast, sensitive and accurate integration of single-cell data with Harmony. Nat. Methods 16, 1289–1296 (2019).

32. Robinson, M. D., McCarthy, D. J. & Smyth, G. K. edgeR: a Bioconductor package for differential expression analysis of digital gene expression data. Bioinformatics 26, 139–140 (2010).

33. Germain, P.-L., Lun, A., Garcia Meixide, C., Macnair, W. & Robinson, M. D. Doublet identification in single-cell sequencing data using scDblFinder. F1000Research 10, 979 (2022).

34. Hao, Y. et al. Dictionary learning for integrative, multimodal and scalable single-cell analysis. Nat. Biotechnol. 42, 293–304 (2024).

35. Schep, A. N., Wu, B., Buenrostro, J. D. & Greenleaf, W. J. chromVAR: inferring transcription-factor-associated accessibility from single-cell epigenomic data. Nat. Methods 14, 975–978 (2017).

36. Huang, X. & Huang, Y. Cellsnp-lite: an efficient tool for genotyping single cells. Bioinformatics 37, 4569–4571 (2021).

37. 10x Genomics. Cell Ranger ARC. (2026).

38. Germain, P.-L. betterChromVAR. (2026) doi:10.18129/B9.bioc.betterChromVAR.

39. Granja, J. M. et al. ArchR is a scalable software package for integrative single-cell chromatin accessibility analysis. Nat. Genet. 53, 403–411 (2021).

40. Thibodeau, A. et al. AMULET: a novel read count-based method for effective multiplet detection from single nucleus ATAC-seq data. Genome Biol. 22, (2021).

41. Wang, G., Sarkar, A., Carbonetto, P. & Stephens, M. A simple new approach to variable selection in regression, with application to genetic fine mapping. J. R. Stat. Soc. Ser. B Stat. Methodol. 82, 1273–1300 (2020).

42. Chen, Y., Chen, L., Lun, A. T. L., Baldoni, P. L. & Smyth, G. K. edgeR v4: powerful differential analysis of sequencing data with expanded functionality and improved support for small counts and larger datasets. Nucleic Acids Res. 53, gkaf018 (2025).

43. Orchestrating high-throughput genomic analysis with Bioconductor | Nature Methods. https://www.nature.com/articles/nmeth.3252.

44. Jin, S., Plikus, M. V. & Nie, Q. CellChat for systematic analysis of cell–cell communication from single-cell transcriptomics. Nat. Protoc. 20, 180–219 (2025).

45. Farh, K. K.-H. et al. Genetic and epigenetic fine mapping of causal autoimmune disease variants. Nature 518, 337–343 (2015).

